# CDKN2A/B Deletion Predicts Overall Survival in Gastrointestinal Stromal Tumor

**DOI:** 10.64898/2026.12.21.26371195

**Authors:** Joyce Camellia Chi, Yasmine Kamgarhaghighi, Karly Chan, Jenny Zhao, Andreana Leow, Lillian Zhi, Janet Song, Shreyas Kudrimoti, Baoxin Liang, Maggie Zhou, Nam Bui, Kristen Ganjoo, Minggui Pan

## Abstract

Loss of the *CDKN2A/CDKN2B* locus has been associated with overall survival (OS) in gastrointestinal stromal tumor (GIST) in two small or genotype-restricted cohorts. Neither cohort addressed the objection that this deletion is enriched in metastatic and heavily mutated specimens and could therefore appear prognostic because of how the tumor was sampled. We analyzed 470 patients with GIST and a recorded survival interval in the 2026 MSK-IMPACT public data freeze. We used Cox regression modeling to examine the association between each recurrently altered gene and OS, unadjusted and adjusted for specimen type, log non-silent mutation count, *KIT*/*PDGFRA*/wild-type genotype, age and sex, with Benjamini-Hochberg control across the 29 genes tested. *CDKN2A/B* deep deletion was present in 106 of 470 patients (22.6%) and was associated with worse OS, HR = 3.14 [95% CI, 2.06-4.79] unadjusted and HR = 2.15 [95% CI, 1.32-3.49] fully adjusted. The *CDKN2A/B* probes were the only alterations with a false discovery rate below 0.1 after adjustment. The deletion was more common in metastatic than in primary specimens (40.0% versus 13.1%), but the association persisted among primary specimens alone (HR = 2.43 [95% CI, 1.06-5.58]). *TP53* and *PTEN*, examined as comparator genes, were not associated with OS before or after adjustment. Our data show that *CDKN2A/B* deletion is the only alteration in this cohort whose association with OS persists after adjustment for specimen type and other measured covariates.

**Simple Summary:** ,Gastrointestinal stromal tumor (GIST) is usually driven by a mutation in the KIT or PDGFRA gene and the risk a tumor carries is estimated from tumor size, how fast its cells divide, and where it arose in the gastrointestinal tract. Loss of a small region of chromosome 9 that contains the CDKN2A and CDKN2B genes has often been proposed as an additional marker of poor outcome, but the evidence that it predicts how long patients live is limited. There is also an alternative explanation. This deletion becomes more common as the disease advances, so tumors that carry it are more likely to be sampled late and to carry more mutations overall. In this study, we analyzed 470 patients whose tumors were sequenced at a single center and found that the deletion was associated with shorter survival even,after we accounted for whether the sample came from the original tumor or from a site of spread how many mutations it carried, and the age, sex and tumor genotype of the patient. It was the only alteration among the 29 we tested that remained associated with survival after this adjustment, and .it can be detected on gene panels that are already used in routine care

## 1. Introduction

Risk stratification in gastrointestinal stromal tumor (GIST) is based on tumor size, mitotic rate and anatomic site [1,2], and *KIT* and *PDGFRA* genotype guides treatment [3,4]. Genomic events beyond the primary driver have been proposed as additional prognostic markers, and the *CDKN2A/CDKN2B* locus at 9p21 is the one most frequently nominated. Deletion of this locus has been associated with shorter disease-free survival, with metastasis, and with progression from low-risk to high-risk disease [5–10].

Evidence that this deletion predicts overall survival (OS) is more limited. Two cohorts have reported an OS hazard ratio, one in 36 patients with unresectable or recurrent disease [11] and one in a subset of metastatic *KIT*-mutant tumors within a commercial profiling series [12]. Both studies have the same limitation. *CDKN2A* loss accumulates as the disease progresses, so tumors that carry it are disproportionately sampled at metastasis and after treatment. Such specimens also carry more mutations overall, and any alteration-defined marker can therefore appear prognostic because of detection opportunity alone. Neither report describes adjusting for either factor.

The goal of this study was to investigate whether the association between *CDKN2A/B* deletion and OS persists after adjustment for specimen type and mutational burden, using a large single-institution cohort that was unrestricted by genotype and contained both primary and metastatic specimens. To avoid selective reporting, we applied the same adjustment to every recurrently altered gene in the cohort. We also report *TP53* and *PTEN*, two genes that we had separately investigated as candidate prognostic markers in other malignancies [13–15], as comparator genes.

## 2. Materials and Methods

We used the 2026 MSK-IMPACT public data freeze (MSK-IMPACT 50K Clinical Sequencing Cohort; cBioPortal study identifier msk_impact_50k_2026, accessed November 2026) [16–18] and selected all samples annotated as gastrointestinal stromal tumor, 635 samples from 520 patients. Analyses were performed at the patient level. Patients with a recorded overall survival interval were retained, which gave 470 patients with 88 deaths and a median follow-up of 27.4 months. MSK-IMPACT is a tumor/normal paired assay, so the reported mutations are somatic. All panel versions in use interrogate *CDKN2A, CDKN2B, TP53* and *PTEN*, so coverage was uniform across all patients analyzed.

A gene was considered altered in a patient if any sample from that patient carried a non-silent mutation, a deep deletion (copy-number call of −2), or a high-level amplification (+2). Silent, intronic, untranslated-region, flanking and intergenic calls were excluded. Shallow copy-number loss was not counted, because on a targeted panel it is not reliably separable from ploidy and purity effects. *CDKN2A/B* deletion was defined as a deep deletion of *CDKN2A* or *CDKN2B*. The locus is also represented by p14ARF and p16INK4A probes, which are reported separately in Table 2 and track the same event.

Specimen type was dichotomized as metastatic or locally recurrent versus primary. A patient was classified as metastatic if any sequenced sample was metastatic or locally recurrent, so the primary stratum contains only patients all of whose samples were primary. Three samples had no recorded specimen type and were counted as primary. Mutational burden was the per-sample count of non-silent mutations, entered as log(1 + count). Genotype was assigned as *KIT*-mutant, *PDGFRA*-mutant in the absence of a *KIT* mutation, or wild-type/other, counting non-silent mutations only. Age at diagnosis and sex were included, and both were recorded for all 470 patients, so no covariate values were missing. Tumor size, mitotic rate, and risk group are not recorded in this data freeze.

We used Cox proportional hazards regression modeling to examine the association between each gene and OS. Every gene altered in at least 10 patients and with at least 3 deaths among altered patients was tested, which gave 29 testable genes, each in an unadjusted model and in a model containing all five covariates. The Benjamini-Hochberg procedure was applied separately to the unadjusted and the adjusted P values. Pre-specified sensitivity analyses for *CDKN2A/B* were fitted within primary and within metastatic specimens separately. Collinearity with mutational burden was assessed by Spearman correlation. The analyses were performed using Python 3.13 with pandas 2.3.3, NumPy 2.5.3, SciPy 1.18.1, statsmodels 0.15.0 and lifelines 0.30.3 [19]. The analysis code and the derived per-patient table are provided as Supplementary Material.

This study analyzed only publicly available, de-identified data and did not require institutional review board approval.

## 3. Results

### 3.1. Demographics

There were 470 patients, of whom 361 were *KIT*-mutant, 43 *PDGFRA*-mutant and 66 wild-type or other. Of these, 165 patients contributed a metastatic or locally recurrent specimen and 305 contributed a primary specimen (Table 1). Median age at diagnosis was 56 years (IQR, 47-66) and 250 patients (53.2%) were male. In a model containing all covariates and no gene term, the dominant predictor of death was specimen type (HR = 3.69, [95% CI, 2.21-6.18], P < .001), followed by wild-type genotype relative to *KIT* (HR = 1.95, [95% CI, 0.99-3.83], P = .053), male sex (HR = 1.63, [95% CI, 1.04-2.55], P = .032), log mutational burden (HR = 1.67, [95% CI, 1.00-2.79], P = .051) and age (HR = 1.02 per year, [95% CI, 1.00-1.04], P = .018). Carrying two or more *KIT* mutations, a crude proxy for secondary resistance mutations, was not associated with an OS difference (HR = 1.29, [95% CI, 0.74-2.27]).

**Table 1.**
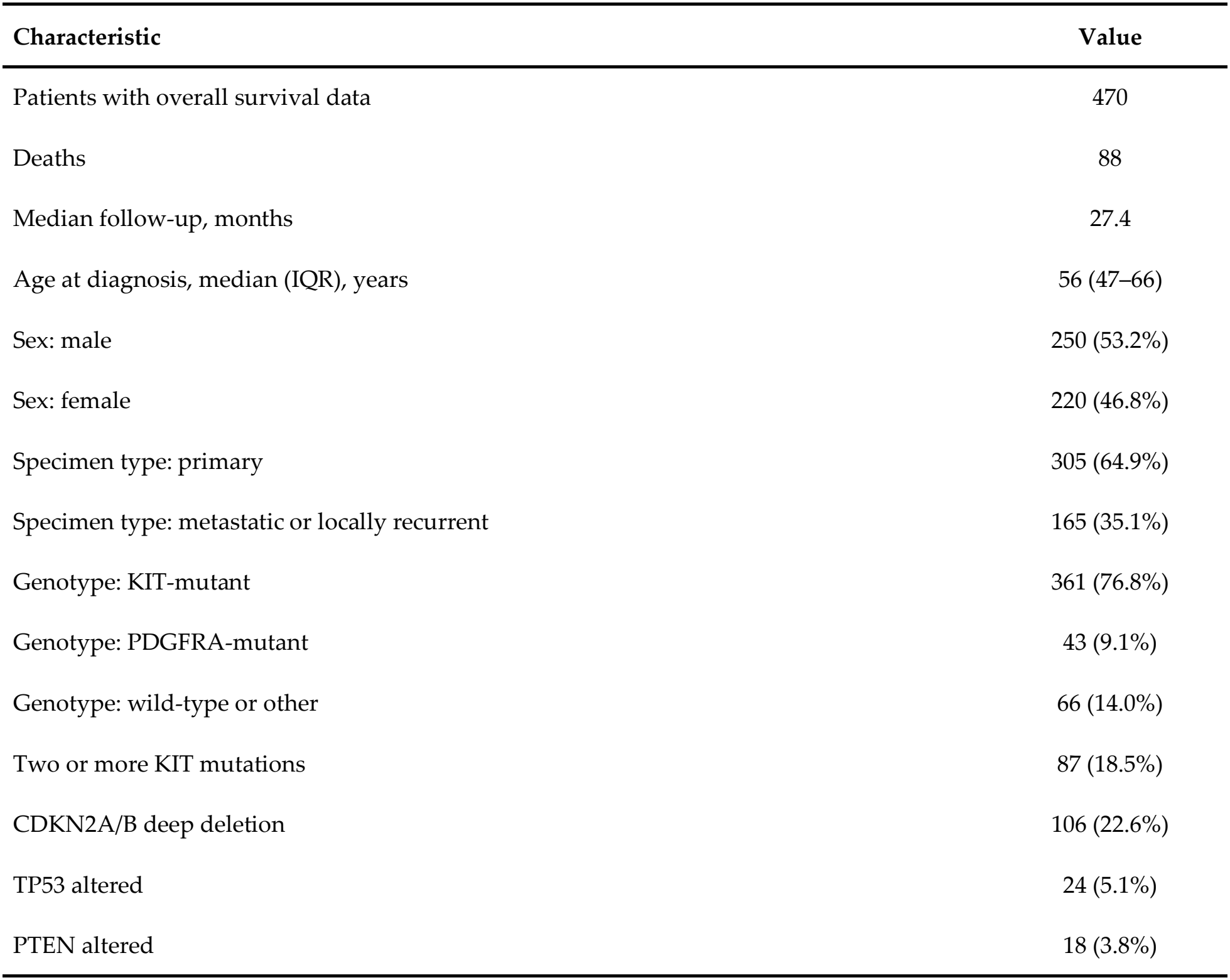
Cohort characteristics. Derived from the 2026 MSK-IMPACT public data freeze, 635 GIST samples from 520 patients, restricted to those with a recorded survival interval.

| **Characteristic** | **Value** |
|---|---|
| Patients with overall survival data | 470 |
| Deaths | 88 |
| Median follow-up, months | 27.4 |
| Age at diagnosis, median (IQR), years | 56 (47–66) |
| Sex: male | 250 (53.2%) |
| Sex: female | 220 (46.8%) |
| Specimen type: primary | 305 (64.9%) |
| Specimen type: metastatic or locally recurrent | 165 (35.1%) |
| Genotype: KIT-mutant | 361 (76.8%) |
| Genotype: PDGFRA-mutant | 43 (9.1%) |
| Genotype: wild-type or other | 66 (14.0%) |
| Two or more KIT mutations | 87 (18.5%) |
| CDKN2A/B deep deletion | 106 (22.6%) |
| TP53 altered | 24 (5.1%) |
| PTEN altered | 18 (3.8%) |

### 3.2. Pattern of Gene Alteration

Of the 29 testable genes, 8 were nominally associated with OS in unadjusted models and 5 remained nominally associated after adjustment (Table 2). After false discovery rate control, 6 genes met a threshold of 0.1 unadjusted and 4 did so after adjustment, all 4 being probes of the *CDKN2A/CDKN2B* locus. *AKT1* was nominally significant in the adjusted model (HR = 2.44, [95% CI, 1.12-5.33], P = .025), but it did not survive correction for multiple testing across the 29 genes (q = .148).

**Table 2.** Genes associated with overall survival, unadjusted and adjusted. Ten of 29 tested genes shown, ordered by unadjusted P value, with TP53 and PTEN included as comparator genes. Adjusted models contain specimen type, log non-silent mutation count, KIT/PDGFRA/wild-type genotype, age, and sex. q, Benjamini-Hochberg false discovery rate across the 29 unadjusted or the 29 adjusted tests, respectively. The four CDKN2A/B probes represent the same 9p21 deletion. The CDKN2A row counts any non-silent mutation, deep deletion, or high-level amplification of CDKN2A (n = 108), following the definition of an altered gene in Section 2; the composite CDKN2A/B deletion variable used in Table 3 counts deep deletions of CDKN2A or CDKN2B only (n = 106). The difference is two patients whose only CDKN2A event was a non-silent mutation; no CDKN2A amplification was present in the cohort.

| **Gene** | **Altered** | **Deaths** | **Unadjusted HR (95% CI)** | **Unadj. P** | **Unadj. q** | **Adjusted HR (95% CI)** | **Adj. P** | **Adj. q** |
|---|---|---|---|---|---|---|---|---|
| CDKN2B | 89 | 34 | 3.44 (2.24–5.29) | 1.7 × 10<sup>-8</sup> | 5.0 × 10<sup>-7</sup> | 2.19 (1.34–3.58) | .002 | .039 |
| CDKN2A | 108 | 38 | 3.06 (2.01–4.67) | 2.1 × 10<sup>-7</sup> | 2.4 × 10<sup>-6</sup> | 2.04 (1.26–3.33) | .004 | .039 |
| CDKN2A p14ARF | 104 | 37 | 3.05 (2.00–4.66) | 2.5 × 10<sup>-7</sup> | 2.4 × 10<sup>-6</sup> | 2.09 (1.29–3.39) | .003 | .039 |
| CDKN2A p16INK4A | 101 | 36 | 3.02 (1.97–4.62) | 3.7 × 10<sup>-7</sup> | 2.7 × 10<sup>-6</sup> | 2.00 (1.23–3.25) | .005 | .040 |
| MAX | 25 | 10 | 2.41 (1.25–4.66) | .009 | .051 | 1.85 (0.93–3.67) | .077 | .320 |
| ARID1A | 13 | 5 | 3.16 (1.28–7.81) | .013 | .061 | 1.78 (0.71–4.44) | .218 | .682 |
| AKT1 | 21 | 7 | 2.40 (1.11–5.22) | .026 | .109 | 2.44 (1.12–5.33) | .025 | .148 |
| RB1 | 31 | 11 | 2.01 (1.07–3.79) | .030 | .109 | 1.18 (0.60–2.31) | .638 | .805 |
| TP53 | 24 | 8 | 1.88 (0.91–3.89) | .089 | .235 | 1.38 (0.64–2.98) | .415 | .682 |
| PTEN | 18 | 6 | 1.46 (0.64–3.36) | .370 | .596 | 0.70 (0.29–1.67) | .423 | .682 |

### 3.3. Deep Deletion of CDKN2A and CDKN2B

Deep deletion of *CDKN2A* or *CDKN2B* was present in 106 of 470 patients (22.6%), among whom there were 38 deaths. The p16INK4A probe was deleted in 101 of these patients and *CDKN2B* in 89, and no patient carried a *CDKN2B* deletion without a *CDKN2A* deletion. The unadjusted HR for OS was 3.14, [95% CI, 2.06-4.79], P = 1.1 × 10^−7^. Adding log mutational burden reduced it to 2.50, [95% CI, 1.62-3.87], and adding specimen type instead gave 2.20, [95% CI, 1.42-3.40]. The fully adjusted estimate was 2.15, [95% CI, 1.32-3.49], P = .002 (Table 3).

**Table 3.** CDKN2A/B deletion and overall survival, by model and specimen stratum. The fully adjusted model contains specimen type, log non-silent mutation count, genotype, age, and sex. Stratum-specific models contain log mutational burden, age, and sex. CDKN2A/B deletion was present in 40.0% of metastatic and 13.1% of primary specimens.

| **Model or stratum** | **n** | **Deaths** | **HR (95% CI)** | **P** |
|---|---|---|---|---|
| Unadjusted | 470 | 88 | 3.14 (2.06–4.79) | 1.1 × 10<sup>−7</sup> |
| + log mutational burden | 470 | 88 | 2.50 (1.62–3.87) | 3.8 × 10<sup>−5</sup> |
| + specimen type | 470 | 88 | 2.20 (1.42–3.40) | .0004 |
| Fully adjusted | 470 | 88 | 2.15 (1.32–3.49) | .002 |
| Primary specimens only | 305 | 27 | 2.43 (1.06–5.58) | .036 |
| Metastatic or recurrent only | 165 | 61 | 1.60 (0.94–2.72) | .083 |

### 3.4. Specimen Context

The deletion was substantially more common in metastatic than in primary specimens (40.0% versus 13.1%). The association nonetheless persisted among primary specimens alone. In that group, 40 of 305 patients had the deletion, and 9 of the 27 deaths in the group occurred among them. The HR adjusted for mutational burden, age and sex was 2.43, [95% CI, 1.06-5.58], P = .036, log-rank P = .002. Among metastatic and recurrent specimens, the estimate was directionally concordant but did not reach significance (HR = 1.60, [95% CI, 0.94-2.72], P = .083, log-rank P = .013) (Figure 1). The correlation between the deletion and mutational burden was modest (Spearman r = 0.295; median non-silent mutation count 3 versus 2; P = 1.7 × 10^−10^). Specimen type remained the dominant term in the model containing all covariates, which is the basis for including it in every gene-level model (Figure 2).

**Figure 1.**
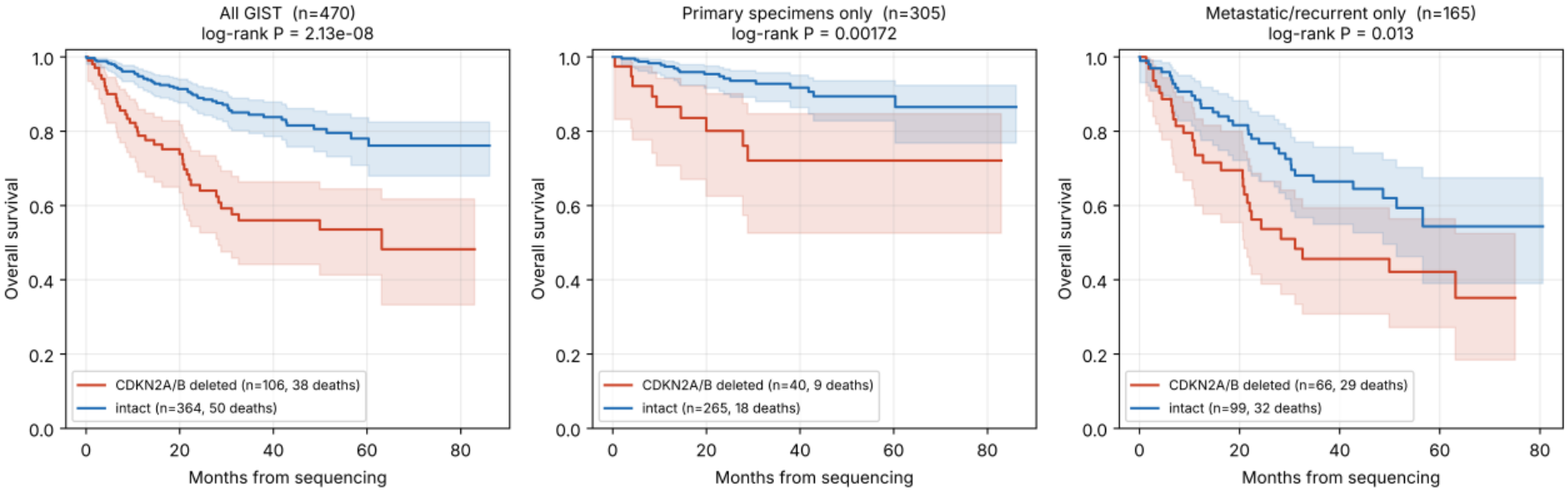
Overall survival by CDKN2A/B deep deletion status in GIST, in the whole cohort and within specimen strata. Kaplan-Meier estimates of overall survival measured from the date of sequencing, for patients with and without deep deletion of CDKN2A or CDKN2B. Left, all 470 patients; center, the 305 patients whose sequenced specimen was a primary tumor; right, the 165 whose specimen was metastatic or locally recurrent. Shaded bands are 95% confidence intervals. The association persists within primary specimens, where enrichment of deletion in advanced-stage sampling cannot account for it.

### 3.5. TP53 and PTEN Alterations

*TP53* was altered in 24 patients (5.1%) and *PTEN* in 18 patients (3.8%). Neither was associated with an OS difference before or after adjustment. For *TP53*, the unadjusted HR was 1.88, [95% CI, 0.91-3.89] and the adjusted HR was 1.38, [95% CI, 0.64-2.98]; for *PTEN* they were 1.46, [95% CI, 0.64-3.36] and 0.70, [95% CI, 0.29-1.67]. There were 8 and 6 deaths among altered patients respectively, so these analyses had limited power to detect associations of the size observed for *CDKN2A/B*.

**Figure 2.**
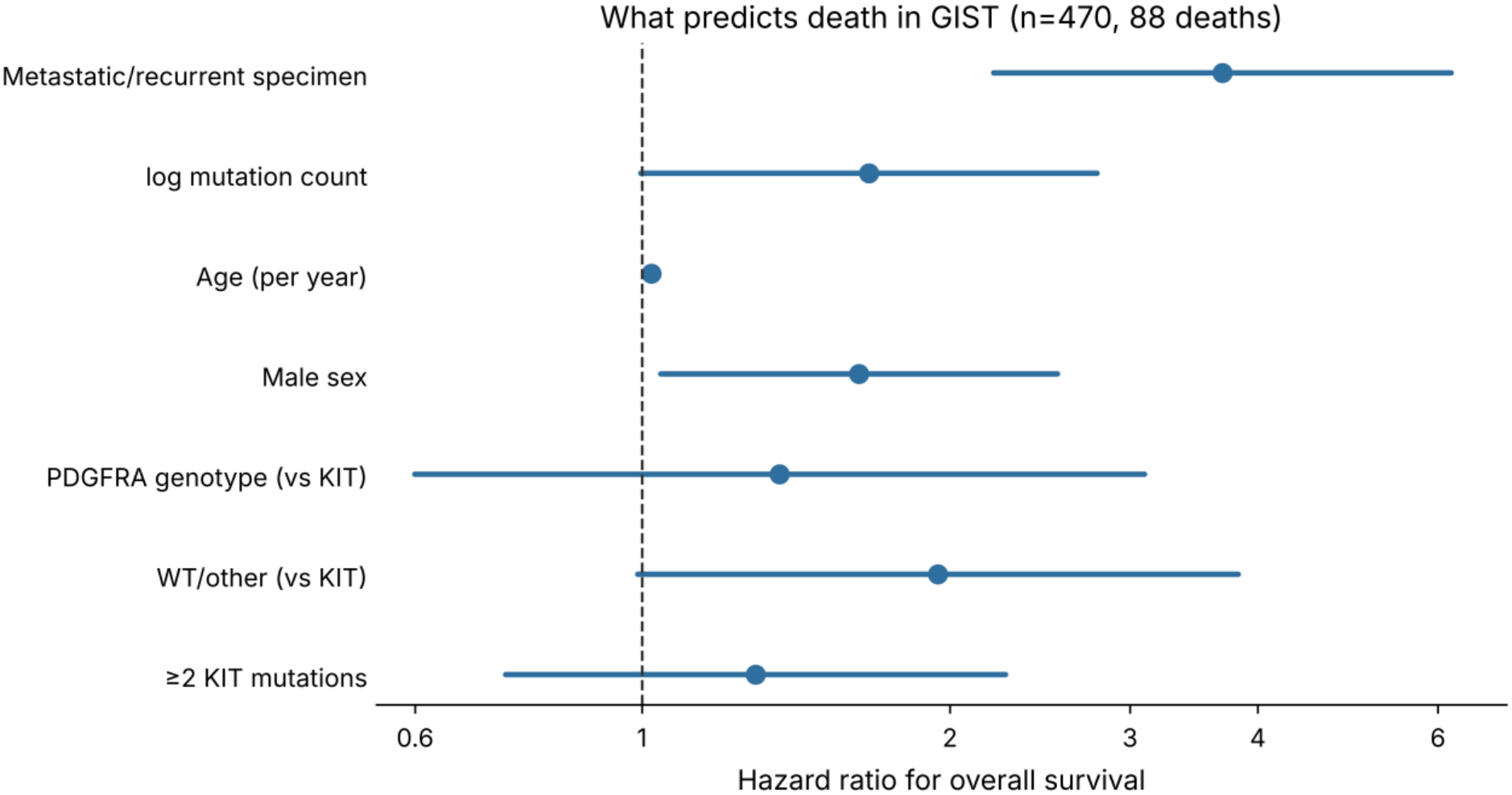
Covariate effects on overall survival in GIST. Hazard ratios with 95% confidence intervals from a single Cox model containing specimen type, log non-silent mutation count, age, sex, genotype relative to KIT-mutant, and the presence of two or more KIT mutations. Specimen type is the dominant term, which is the basis for including it in every gene-level model

## 4. Discussion

In this study using a large single-institution cohort of 470 patients with GIST, we have shown that deletion of the *CDKN2A/CDKN2B* locus was the only recurrent genomic alteration whose association with OS persisted after adjustment for specimen type, mutational burden, genotype, age and sex. The adjusted HR of 2.15 lies between the two previously published estimates, 3.09, [95% CI, 1.17-8.18] in 36 patients with unresectable or recurrent disease [11] and 1.73, [95% CI, 1.04-2.89] in a metastatic *KIT*-mutant subset of a commercial profiling series [12], with a narrower confidence interval than either and in a cohort that was unrestricted by genotype and included primary as well as advanced disease. The comparator cohorts differed from ours in eligibility and in assay platform, so these are descriptive comparisons rather than head-to-head ones. A third series points in the other direction. In a biomarker-driven phase II trial of palbociclib in imatinib- and sunitinib-refractory GIST, *CDKN2A* status was not associated with OS among the 54 screened patients with interpretable array comparative genomic hybridization (log-rank P = .38) [20].

The direction of this association is not new. It has been supported by the disease-free survival and metastasis literature for over a decade, and two cohorts have now reported an OS signal. What our data add is evidence that the signal is not an artifact of sampling context. *CDKN2A/B* loss accumulates as the disease progresses and was three times more common in metastatic than in primary specimens in our cohort, so an unadjusted comparison between deleted and intact tumors is in part a comparison between advanced and early disease. We addressed this directly by restricting the analysis to primary specimens, and the association persisted.

Applying the same adjustment to every recurrently altered gene prevents selective reporting. We had separately examined *TP53* and *PTEN* as candidate prognostic markers in other malignancies [13–15]. Neither was associated with OS in this cohort, before or after adjustment. Both were infrequent, with 8 and 6 deaths, respectively, among altered patients, so these null results reflect limited power and do not by themselves show that the adjustment separates true from spurious associations. Our data suggest that reports of gene-level outcome associations in panel-sequenced cohorts should include specimen type and mutational burden as a minimum adjustment set [21–23]. In our cohort, tumors with more mutations overall tended to have shorter survival (HR = 1.67, [95% CI, 1.00-2.79]), an effect of roughly the same size as the gene-level associations it can be mistaken for.

Our study has limitations. Survival was measured from the date of sequencing rather than from diagnosis in this cohort and in both comparator cohorts, so patients had to survive long enough to be sequenced. Absolute survival is therefore not interpretable, and the comparison is valid only to the extent that *CDKN2A/B* status does not predict the interval from diagnosis to sequencing, which the enrichment in metastatic specimens suggests it may. The cohort came from a single institution and a single platform. Tumor size, mitotic rate and risk group are not available in this data freeze, so we could not determine whether *CDKN2A/B* loss adds to conventional risk stratification, which is the question most relevant to clinical use and the natural next study. The within-primary result rests on 9 deaths among patients with the deletion. Treatment history is also not available, so we could not account for differences in treatment exposure or distinguish a prognostic association from a treatment-predictive effect of *CDKN2A/B* loss. Finally, the covariate lists of both prior OS reports could not be retrieved; we state that they do not report adjusting for specimen type or mutational burden, and we do not claim that they failed to do so. Our study also has strengths. The cohort is larger than either prior OS report, was unrestricted by genotype, and contained both primary and metastatic specimens, and the same adjustment was applied to all 29 recurrently altered genes rather than to *CDKN2A/B* alone.

## 5. Conclusions

In summary, our study demonstrates that *CDKN2A/B* deletion is common in GIST, is detectable on gene panels already used in routine care, and is associated with an approximately two-fold hazard of death after adjustment for specimen type, mutational burden, genotype, age and sex. Whether it refines existing risk stratification, and whether it identifies patients for whom adjuvant strategy should differ, will require a cohort in which tumor size, mitotic rate and treatment exposure are recorded [1,5].

## Author Contributions

Conception and design: Minggui Pan. Data collection and analysis: Joyce Chi, Yasmine Kamgarhaghighi and Minggui Pan. Writing and revision: all authors. All authors approve the manuscript. Accountability: all authors.

## Funding

This research received no external funding.

Institutional Review Board Statement: Ethical review and approval were waived for this study because it analyzed only publicly available, de-identified data.

## Informed Consent Statement

Not applicable.

## Data Availability Statement

All data analyzed in this study are publicly available. The 2026 MSK-IMPACT data freeze was obtained through cBioPortal (study identifier msk_impact_50k_2026, accessed November 2026) [17]. The analysis code and the derived per-patient table are provided as Supplementary Material.

## Acknowledgments

The authors used a generative artificial intelligence assistant (Claude, Anthropic) during preparation of this manuscript, for drafting and revision of the text and for the statistical analysis of the public data freeze. All output was reviewed by the authors, who take full responsibility for the data, the analyses, and the interpretation presented here.

